# Influenza hemagglutinin-binding antibody responses following symptomatic influenza virus infection

**DOI:** 10.64898/2026.12.21.26371128

**Authors:** Brendan Flannery, Kelsey M Sumner, Xutao Deng, Marion Lanteri, Mars Stone, Eduard Grebe, Valerie Green, Sarah E. Smith-Jeffcoat, Jefferson M. Jones, Claire M. Midgley, Monica Epperson, Ashley M Price, Min Z Levine, Emma K Noble, Brian Gurbaxani, Sascha Ellington, Jessie R. Chung, Melissa Coughlin, Michael P Busch

## Abstract

We describe application of a quantitative immunoassay to measure influenza virus hemagglutinin binding antibody in serum samples from 85 adult patients with laboratory-confirmed influenza A(H1N1)pdm09, A(H3N2) or B/Victoria and 79 influenza-negative patients. On average, antibody concentration against homologous influenza hemagglutinin increased 4.3- to 12.9-fold in paired acute- and convalescent case patient sera, with higher mean fold antibody rise among unvaccinated (range, 5.5 to 13.4) compared with influenza vaccinated patients (3.2 to 12.0). Influenza A case patient sera showed limited cross-reactivity with heterologous influenza A virus subtype-specific hemagglutinin. Case patients had lower acute serum antibody concentrations against homologous hemagglutinin than influenza-negative patients.

**Summary:** By quantitative binding antibody immunoassay, anti-hemagglutinin antibody increased 4- to 13-fold following influenza virus infection in adults, suggesting potential applications in comparative influenza vaccine immunogenicity and seroepidemiologic studies.

## BACKGROUND

Influenza hemagglutinin (HA) is a major surface-exposed viral protein responsible for binding sialic acid residues on epithelial cells in the upper respiratory tract. Randomized influenza vaccine trials and human challenge studies found that antibodies that block viral binding to receptors on human epithelial cells correlate with decreased risk of influenza virus infection [1–3]. Presence of immunoglobulin G (IgG) antibodies that bind to influenza hemagglutinin correlate with virus neutralization titers and are associated with protection against symptomatic influenza virus infection [4, 5]. Immunoassays to quantify influenza viral protein-binding IgG antibodies include the hemagglutination inhibition assay (HI), which titrates human antibody concentrations necessary to block agglutination of red blood cells by influenza viruses. HI titers, as well as assays based on virus neutralization, are specific to influenza hemagglutinin antigens and are widely used to characterize antigenic evolution of influenza viruses but are lower throughput and more complex than direct measurement of HA-binding antibody.

Following the emergence of SARS-CoV-2, commercial immunoassays were developed and validated for quantification of IgG antibodies that bind to multiple SARS-CoV-2 spike protein and nucleocapsid protein antigens. SARS-CoV-2 spike protein binding antibody concentrations correlated with observed risk of laboratory-confirmed SARS-CoV-2 infection [6–8] and SARS-CoV-2 virus neutralization titers used to propose serologic correlates of protection and measure antibody response to COVID-19 vaccination [9, 10]. Use of quantitative SARS-CoV-2 binding antibody immunoassays has generated interest in potential applications of multiplexed immunoassays for characterization of humoral responses to influenza and other respiratory virus infections.

High-throughput multiplexed immunoassays provide advantages for simultaneous measurement of binding antibody concentrations against multiple influenza virus-specific HA protein antigens. Potential applications for seroepidemiologic studies require testing with serum specimens from patients with laboratory-confirmed influenza. We describe use of a commercial immunoassay for quantification of specific HA protein-binding IgG antibodies in sera collected from patients with laboratory-confirmed influenza and influenza-negative patients with acute respiratory illness.

## MATERIALS AND METHODS

Between November 2023 and April 2024, adult patients aged ≥18 years presenting with acute respiratory illness to outpatient settings in the US Influenza Vaccine Effectiveness Network provided respiratory swabs for influenza virus detection; a subset also provided blood specimens for serologic testing [11]. Respiratory specimens (combined nasal and throat swabs) were tested for influenza A and B using real-time reverse-transcription polymerase chain reaction (rRT-PCR). Influenza A viruses were subtyped by rRT-PCR using CDC assays as previously described [12]. Patients were classified as infected with influenza virus (cases) or uninfected (test-negative controls) based on rRT-PCR results. Receipt of current season (2023–2024) influenza vaccination at least 14 days before illness onset was verified using electronic immunization records.

For serologic testing, we identified paired acute and convalescent sera from enrolled adult patients with laboratory-confirmed influenza A(H1N1)pdm09, A(H3N2) or B/Victoria during the 2023–2024 season. For comparison, we selected a random sample of rRT-PCR-negative adult patients who provided blood specimens at enrollment, without stratification by influenza vaccination status. Acute sera were collected at study enrollment within 7 days of onset of respiratory illness. Convalescent sera were obtained from influenza case patients during a follow-up visit. Patient serum was separated and aliquoted at study sites, shipped on dry ice to the US Centers for Disease Control and Prevention (CDC), and stored at −70°C before shipping to Creative Testing Solutions (CTS) in Tempe, Arizona for serologic testing.

### Binding assay

Influenza virus-specific HA protein binding immunoglobulin G (IgG) antibody concentrations were measured using the MESO Sector S 600 detection system (Meso Scale Discovery [MSD], Rockland, Maryland). Custom assay plates prepared by the manufacturer contained three influenza virus-specific recombinant HA protein antigens from 2025–2026 Northern Hemisphere vaccine reference viruses (A/Wisconsin/67/2022[H1N1]pdm09, A/District of Columbia/27/2023[H3N2] and B/Austria/1359417/2021[B/Victoria-lineage]) covalently coupled to carboxylated microspheres. Patient sera were tested at 1:25,000 dilution in single wells. Each assay plate contained calibration and reference standards to convert electrochemiluminescence signal to serum IgG hemagglutinin protein-binding antibody (bAb) concentration in arbitrary units per mL (AU/ml) using Discovery Workbench (Version 4; MSD). MSD assay testing was coordinated by Vitalant Research Institute (VRI) and conducted at Creative Testing Solutions. Testing, quality control, and assay calibration were performed according to the manufacturer’s instructions.

### Statistical analysis

For each influenza virus-specific HA antigen, serum IgG HA-binding antibody concentrations were log_10_ transformed to estimate geometric mean concentration (GMC) and back-transformed to original units. In paired sera from influenza case patients, ratios of convalescent to acute bAb concentrations were log_10_ transformed to estimate geometric mean fold rise (GMFR) with 95% confidence intervals (CI), and back-transformed to mean ratios. We calculated GMFR adjusted for acute IgG bAb concentration using log-linear regression. In case patient sera, GMC and adjusted GMFR were estimated for HA antigens representing the infecting virus type/subtype (homologous HA) and other virus types/subtypes (heterologous HA). In influenza-negative control patient sera, GMC for each HA antigen was calculated overall and by patient influenza vaccination status. We tested for statistical differences between GMC and adjusted GMFR among vaccinated versus unvaccinated case patient sera using Student’s t-test with log-transformed values. To assess antigen cross-reactivity, we calculated the coefficient of determination (R^2^) comparing log_10_ bAb fold-change for homologous and heterologous HA antigens, and proportions of paired sera from influenza case patients with ≥2-fold rise in bAb concentration. Statistical significance was determined at α = 0.05.

All statistical analyses were performed using SAS for Windows version 9.4 (SAS Institute, Inc, Cary, NC) and R version 4.0.3 (R Foundation for Statistical Computing, Vienna, Austria).

### Ethics approvals

The protocol for patient enrollment and specimen collection was reviewed by CDC, deemed not research, and conducted consistent with applicable federal law and CDC policy. Patients provided consent for the future use of specimens for influenza testing. Use of previously collected patient serum samples in MSD immunoassays was determined by CDC to constitute research not involving human subjects.

## RESULTS

A total of 251 serum samples from 165 patients were tested by MSD immunoassay containing three influenza virus HA antigens. Single serum specimens from 79 influenza-negative control patients were collected a median of 3 days (range, 0 to 7 days) after onset of acute respiratory symptoms. Paired sera from 86 confirmed influenza cases (including 40 A(H1N1)pdm09, 28 A(H3N2) and 18 influenza B/Victoria) were collected a median of 3 days (range, 0 to 7 days) and 33 days (range, 22 to 54 days), respectively, after symptom onset. We excluded data from one A(H1N1)pdm09 case-patient without acute serum measurement due to laboratory error. Among 164 included patients, 104 (63%) were female, median age was 40 years (range, 18 to 85 years) and 77 (47%) had received 2023–2024 influenza vaccination at least 14 days before symptom onset (**Supplemental Table S1**).

In acute serum samples, patients with influenza A(H1N1)pdm09, A(H3N2) and B virus infection had lower mean serum IgG antibody concentrations against homologous influenza antigens than influenza-negative patients (**Table; Supplemental Figure S1**). Among influenza-negative patients, serum bAb GMCs against A(H1N1)pdm09 and A(H3N2) HA antigens were higher among influenza vaccinated versus unvaccinated patients.

**TABLE.**
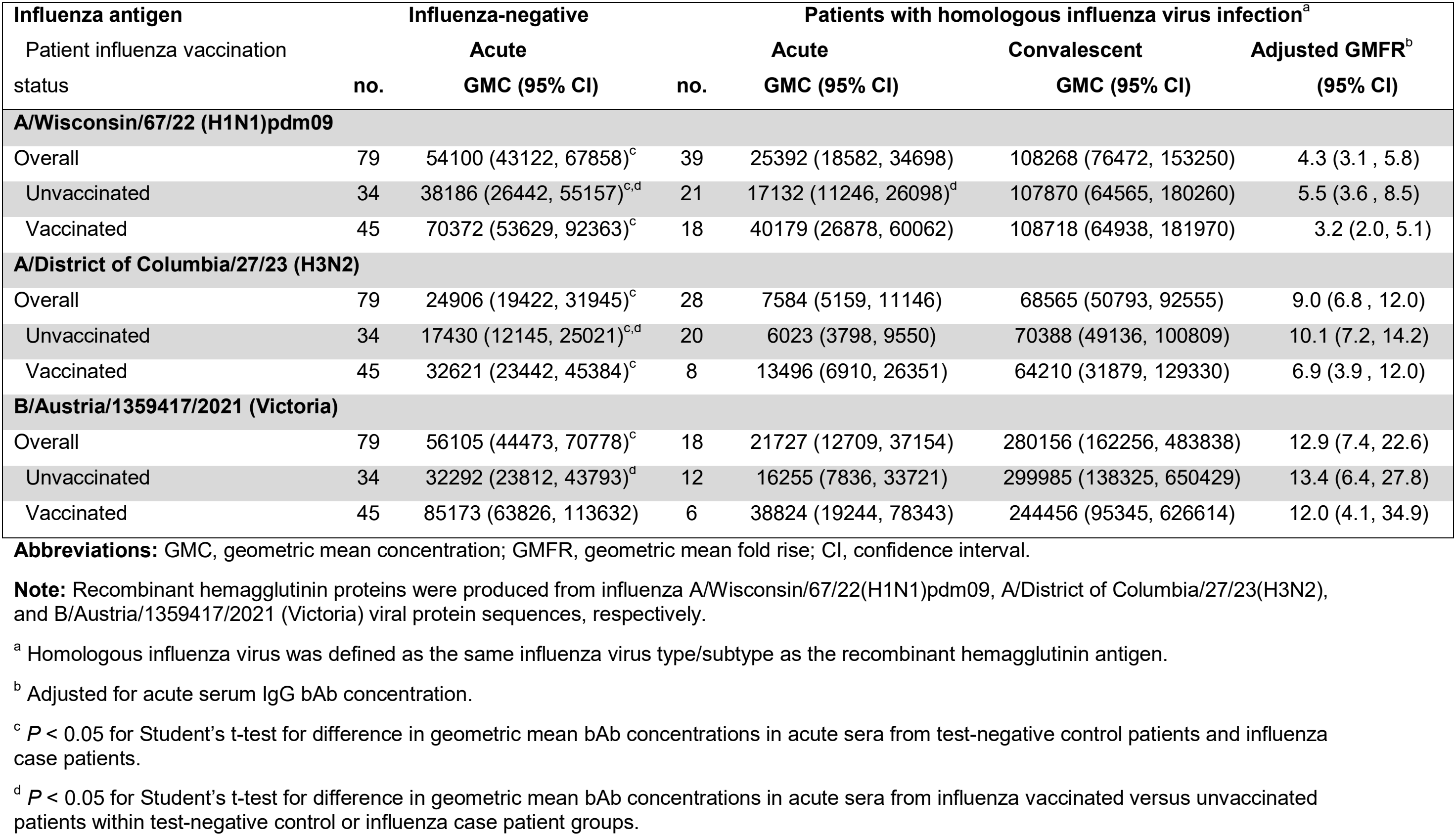
Quantification of influenza virus-specific hemagglutinin binding antibody levels in sera from influenza-negative control and influenza-positive case patients, by 2023–2024 vaccination status.

| **Influenza antigen** | **Influenza-negative** |  | **Patients with homologous influenza virus infection**<sup>a</sup> |  |  |  |
| Patient influenza vaccination status | **Acute** |  | **Acute** |  | **Convalescent** | **Adjusted GMFR**<sup>b</sup> |
|  | **no.** | **GMC (95% CI)** | **no.** | **GMC (95% CI)** | **GMC (95% CI)** | **(95% CI)** |
|---|---|---|---|---|---|---|
| **A/Wisconsin/67/22 (H1N1)pdm09** |  |  |  |  |  |  |
| Overall | 79 | 54100 (43122, 67858)<sup>c</sup> | 39 | 25392 (18582, 34698) | 108268 (76472, 153250) | 4.3 (3.1 , 5.8) |
| Unvaccinated | 34 | 38186 (26442, 55157)<sup>c,d</sup> | 21 | 17132 (11246, 26098)<sup>d</sup> | 107870 (64565, 180260) | 5.5 (3.6 , 8.5) |
| Vaccinated | 45 | 70372 (53629, 92363)<sup>c</sup> | 18 | 40179 (26878, 60062) | 108718 (64938, 181970) | 3.2 (2.0, 5.1) |
| **A/District of Columbia/27/23 (H3N2)** |  |  |  |  |  |  |
| Overall | 79 | 24906 (19422, 31945)<sup>c</sup> | 28 | 7584 (5159, 11146) | 68565 (50793, 92555) | 9.0 (6.8 , 12.0) |
| Unvaccinated | 34 | 17430 (12145, 25021)<sup>c,d</sup> | 20 | 6023 (3798, 9550) | 70388 (49136, 100809) | 10.1 (7.2, 14.2) |
| Vaccinated | 45 | 32621 (23442, 45384)<sup>c</sup> | 8 | 13496 (6910, 26351) | 64210 (31879, 129330) | 6.9 (3.9 , 12.0) |
| **B/Austria/1359417/2021 (Victoria)** |  |  |  |  |  |  |
| Overall | 79 | 56105 (44473, 70778)<sup>c</sup> | 18 | 21727 (12709, 37154) | 280156 (162256, 483838) | 12.9 (7.4, 22.6) |
| Unvaccinated | 34 | 32292 (23812, 43793)<sup>d</sup> | 12 | 16255 (7836, 33721) | 299985 (138325, 650429) | 13.4 (6.4, 27.8) |
| Vaccinated | 45 | 85173 (63826, 113632) | 6 | 38824 (19244, 78343) | 244456 (95345, 626614) | 12.0 (4.1, 34.9) |

**Abbreviations:** GMC, geometric mean concentration; GMFR, geometric mean fold rise; CI, confidence interval.
**Note:** Recombinant hemagglutinin proteins were produced from influenza A/Wisconsin/67/22(H1N1)pdm09, A/District of Columbia/27/23(H3N2), and B/Austria/1359417/2021 (Victoria) viral protein sequences, respectively.
<sup>a</sup> Homologous influenza virus was defined as the same influenza virus type/subtype as the recombinant hemagglutinin antigen.
<sup>b</sup> Adjusted for acute serum IgG bAb concentration.
<sup>c</sup> *P* < 0.05 for Student’s t-test for difference in geometric mean bAb concentrations in acute sera from test-negative control patients and influenza case patients.
<sup>d</sup> *P* < 0.05 for Student’s t-test for difference in geometric mean bAb concentrations in acute sera from influenza vaccinated versus unvaccinated patients within test-negative control or influenza case patient groups.

Paired acute and convalescent sera from case patients showed virus type-specific boosting of IgG bAb to the homologous HA proteins (**Figure**). After adjusting for acute IgG bAb concentration, adjusted GMFRs against all three homologous HA antigens were not significantly higher among unvaccinated versus vaccinated case patients (H1N1: 5.5 versus 3.2, *P* = 0.10; H3N2: 10.1 versus 6.9, *P* = 0.26; B/Victoria: 13.4 versus 12.0, *P* = 0.87) (**Supplemental Table S2**). In each group of case-patient sera, convalescent GMCs did not differ significantly by patient vaccination status.

**FIGURE.**
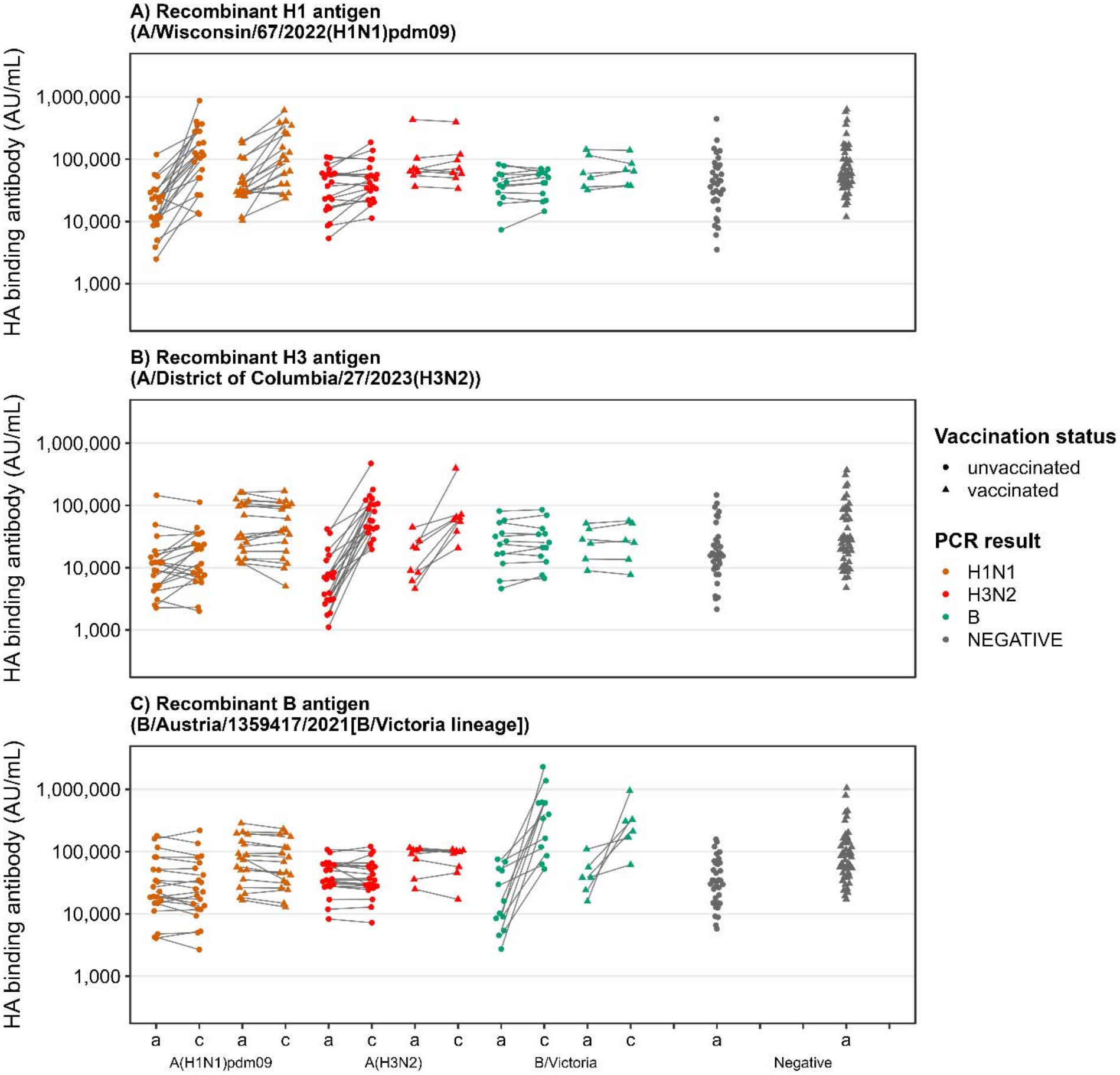
Influenza virus-specific serum IgG antibody concentrations among influenza case-patients during acute illness and convalescence, and influenza-negative patients with acute respiratory illness, by influenza virus antigen and patient influenza vaccination status. IgG antibody concentrations were measured by quantitative immunoassay with three influenza viral hemagglutinin protein antigens (A-C). Serum samples were collected from influenza rRT-PCR-negative control patients and influenza rRT-PCR-positive case patients within 7 days of acute respiratory illness symptom onset, and from influenza case patients 22 to 54 days after symptom onset. A. Serum IgG antibody concentrations against H1 hemagglutinin; B. Serum IgG antibody concentrations against H3 hemagglutinin; C. Serum IgG antibody concentrations against B/Victoria hemagglutinin. Patients 2023–2024 seasonal influenza vaccination status is indicated by symbol: unvaccinated (circle), vaccinated (triangle). Acute- and convalescent serum IgG antibody concentrations from the same patient are connected by solid lines: A(H1N1)pdm09 (orange), A(H3N2) (red) and B/Victoria (green) case patients and influenza-negative control patients (gray).

To evaluate bAb cross-reactivity, we compared fold rise in bAb concentration and proportions of paired case patient sera with ≥2-fold bAb increase against homologous and heterologous hemagglutinin for each set of case-patient sera by patient influenza vaccination status. Among A(H1N1)pdm09 case patients, 32 (82%) had ≥2-fold rise in homologous H1 bAb concentration. Of these, 6 paired sera, all from unvaccinated A(H1N1)pdm09 case patients, showed ≥2-fold rise in heterologous H3 bAb concentration; fold rise in homologous H1 bAb (median, 18.6; range, 5.9 to 83.7) was 2.0 to 17.4 times greater than heterologous H3 bAb (median, 3.0; range, 2.2 to 4.8). Among A(H3N2) case patients, 27 (96%) had ≥2-fold rise in homologous H3 bAb concentration. Of these, paired sera from 5 patients, including four unvaccinated and one vaccinated patient, showed a ≥2-fold rise in heterologous H1 bAb concentration; fold rise in homologous H3 bAb (median, 5.4; range 5.4 to 45.9) was 1.9 to 13.0 times greater than heterologous H1 GMFR (median, 3.1; range 2.0 to 3.7). Among B/Victoria case patient paired sera, 16 (89%) had ≥2-fold rise in homologous B/Victoria bAb concentration; none of the B/Victoria case patient showed ≥2-fold rise in heterologous HA antigen (**Supplemental Table S2**). Among influenza A(H1N1)pdm09 case patients, fold-rise in homologous H1 log_10_ bAb explained 55% of variance in heterologous H3 log_10_ bAb fold change (R^2^, 0.55), compared with 14% of variance in B/Victoria log_10_ bAb fold change (R^2^, 0.14). Among influenza A(H3N2) and B/Victoria case patient sera, log_10_ bAb fold-rise in homologous H3 or B/Victoria HA explained less than 5% of variance in log_10_ bAb fold-rise in heterologous HA bAb concentrations (**Supplemental Figure S2**).

## DISCUSSION

Results of this evaluation suggest potential utility of high throughput quantitative immunoassays for simultaneous measurement of influenza HA protein-binding IgG antibody levels against multiple influenza viruses. Paired sera collected from patients during the first seven days of laboratory-confirmed influenza illness and convalescence 3 to 8 weeks after illness onset demonstrated increased IgG antibody binding to HA of the infecting virus subtype in most case patients. Quantitative binding antibody immunoassays may therefore be useful for characterizing hemagglutinin protein-binding IgG antibody response following influenza virus infection, and potentially for comparing immunogenicity of influenza vaccine types and vaccine formulations. Among control sera, H1 and H3 binding antibody levels were higher among patients with current season influenza vaccination compared to unvaccinated test-negative patients, suggesting potential applications of quantitative influenza HA binding antibody immunoassays in characterization of influenza vaccine response. Comparison between acute sera from case patients and influenza-negative control sera demonstrated lower binding antibody concentrations to homologous HA antigens among influenza case patients. These findings support further evaluation of influenza virus-specific serum IgG concentrations as potential immune correlates in test-negative design studies [13–15].

Overall, boosting of anti-HA antibody concentrations following influenza virus infection was substantially higher against homologous versus heterologous HA antigens. In most patients with laboratory-confirmed influenza, serum IgG bAb concentrations against homologous virus-specific HA antigens increased ≥2-fold from acute illness to convalescence. Immuno-bridging studies are needed to determine feasibility of establishing definitions of seroconversion using quantitative HA-binding antibody immunoassays compared to traditional HI assays, based on which seroconversion is defined as a four-fold HI titer rise with a post-infection or vaccination titer ≥1:40. However, in one-sixth of paired sera from A(H1N1)pdm09 and A(H3N2)-infected patients, HA-binding antibody concentrations increased ≥2-fold to both influenza A subtypes, suggesting that HA bAb immunoassays may be less specific than hemagglutination inhibition or microneutralization assays for determining infecting influenza A virus subtype, seroprevalence or incidence of infection in non-naïve populations. On the other hand, detection of total HA-binding IgG antibody including antibodies that bind conserved or shared HA epitopes may provide useful measures of fold-change in antibody concentrations against antigenically drifted influenza viruses. Additional evaluations of quantitative binding antibody immunoassays are needed with serum specimens from longitudinal cohorts to establish anti-HA antibody boosting thresholds for estimating incidence of influenza virus infection.

These findings are subject to several limitations. Influenza HA protein antigens included in the immunoassay were antigenically similar but differed genetically from influenza viruses that circulated and infected case patients during the 2023-2024 influenza season. Mean fold rise in HA binding antibody concentrations may be higher when antigens used in immunoassays are antigenically matched to the infecting virus. Paired serum specimens were available from adult patients who agreed to an enrollment blood draw and returned for a convalescent blood draw and did not include pediatric sera. Due to small numbers of case patients in each group, we did not adjust for patient characteristics associated with antibody response, such as age, sex and underlying medical conditions. Acute antibody levels may reflect early anamnestic response in some individuals, resulting in an overestimation of antibody concentrations at the time of infection for cases, and underestimation of fold-rise in antibody levels in paired acute and convalescent sera from case patients. This effect was minimized by collecting acute sera within seven days of illness onset. Variable timing of convalescent sera may not have captured peak antibody concentrations, resulting in underestimated fold change. This study was designed to assess applicability of one commercial quantitative multiplex immunoassay for measurement of influenza virus-specific HA-binding IgG antibody concentrations among adult patients. Future studies to determine serologic correlates of protection against influenza could include comparisons between quantitative influenza binding antibody immunoassays and traditional hemagglutination inhibition and virus neutralization assays.

## ACKNOWLEDGMENTS

We thank the investigators from US Influenza Vaccine Effectiveness Network sites (Arizona State University, Valleywise Health, Washington University in St. Louis, University Hospitals Cleveland Medical Center, University of Pittsburgh, and Baylor Scott & White Health) for providing the acute and convalescent sera collected from seasonal influenza infections and influenza-negative controls during 2023–2024 season.

## DISCLAIMER

The findings and conclusions in this report are those of the authors and do not necessarily represent the views of the U.S. Centers for Disease Control and Prevention (CDC). Some authors are federal employees of the United States government, and this work was prepared as part of their official duties. Title 17 U.S.C. 105 provides that copyright protection under this title is not available for any work of the United States Government.

## DATA AVAILABILITY

All data without identifiers produced in the present study are available through a data use agreement upon request to the corresponding author.

## Supplemental Tables and Figures

**Table S1.**
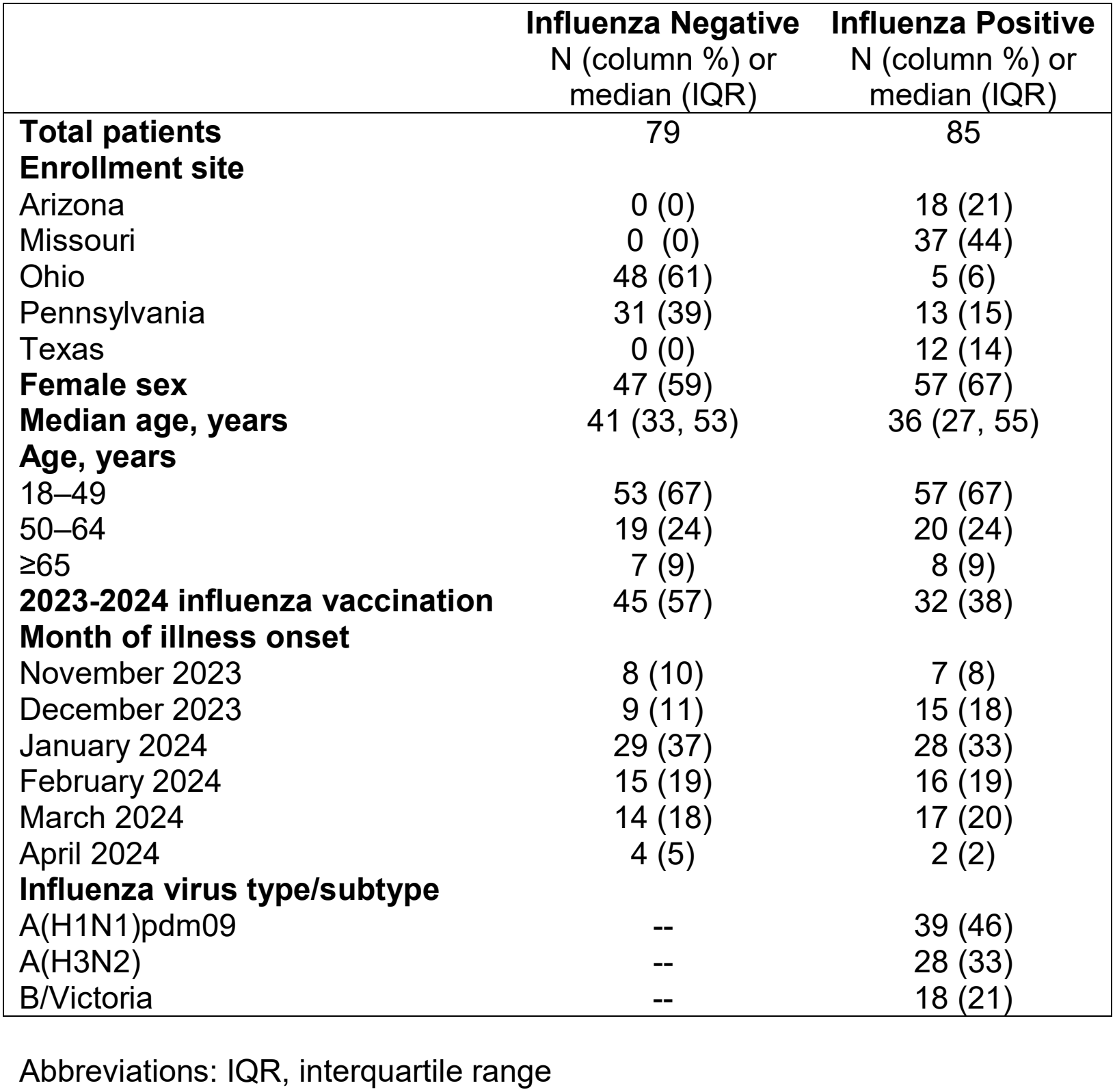
Patient characteristics for influenza-negative control and influenza-positive case serum specimens.

|  | **Influenza Negative**<br>N (column %) or median (IQR) | **Influenza Positive**<br>N (column %) or median (IQR) |
|---|---|---|
| **Total patients** | 79 | 85 |
| **Enrollment site** |  |  |
| Arizona | 0 (0) | 18 (21) |
| Missouri | 0 (0) | 37 (44) |
| Ohio | 48 (61) | 5 (6) |
| Pennsylvania | 31 (39) | 13 (15) |
| Texas | 0 (0) | 12 (14) |
| **Female sex** | 47 (59) | 57 (67) |
| **Median age, years** | 41 (33, 53) | 36 (27, 55) |
| **Age, years** |  |  |
| 18–49 | 53 (67) | 57 (67) |
| 50–64 | 19 (24) | 20 (24) |
| ≥65 | 7 (9) | 8 (9) |
| **2023-2024 influenza vaccination** | 45 (57) | 32 (38) |
| **Month of illness onset** |  |  |
| November 2023 | 8 (10) | 7 (8) |
| December 2023 | 9 (11) | 15 (18) |
| January 2024 | 29 (37) | 28 (33) |
| February 2024 | 15 (19) | 16 (19) |
| March 2024 | 14 (18) | 17 (20) |
| April 2024 | 4 (5) | 2 (2) |
| **Influenza virus type/subtype** |  |  |
| A(H1N1)pdm09 | -- | 39 (46) |
| A(H3N2) | -- | 28 (33) |
| B/Victoria | -- | 18 (21) |

Abbreviations: IQR, interquartile range

**Table S2.**
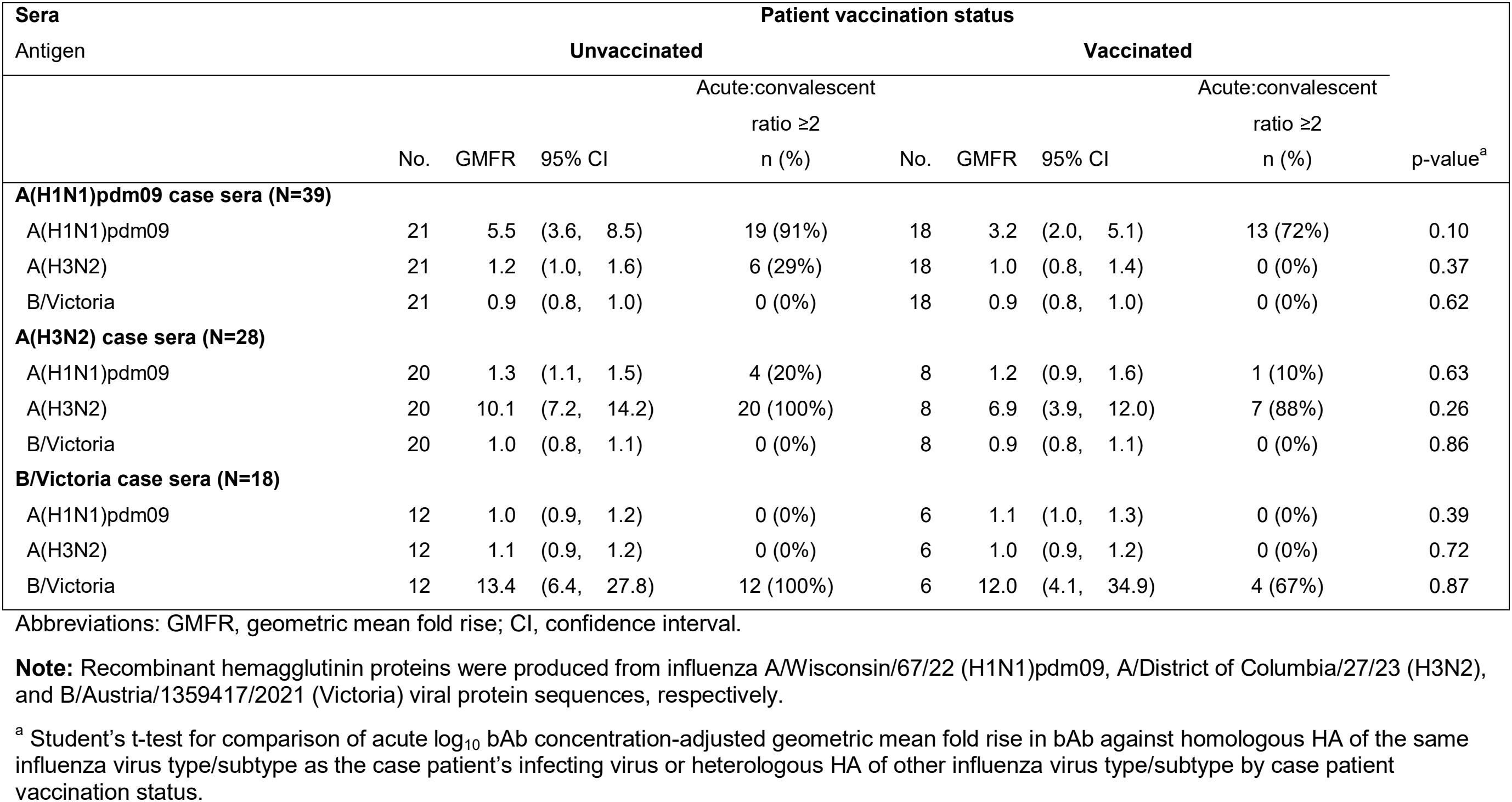
Geometric mean fold rise in influenza virus hemagglutinin (HA) binding antibody in acute and convalescent sera from patients with confirmed influenza virus infection, by virus type/subtype and case-patient vaccination status.

| **Sera** | **Patient vaccination status** |  |  |  |  |  |  |  |  |
| Antigen | **Unvaccinated** |  |  |  | **Vaccinated** |  |  |  |  |
|  | No. | GMFR | 95% CI | Acute:convalescent ratio ≥2<br>n (%) | No. | GMFR | 95% CI | Acute:convalescent ratio ≥2<br>n (%) | p-value<sup>a</sup> |
|---|---|---|---|---|---|---|---|---|---|
| **A(H1N1)pdm09 case sera (N=39)** |  |  |  |  |  |  |  |  |  |
| A(H1N1)pdm09 | 21 | 5.5 | (3.6, 8.5) | 19 (91%) | 18 | 3.2 | (2.0, 5.1) | 13 (72%) | 0.10 |
| A(H3N2) | 21 | 1.2 | (1.0, 1.6) | 6 (29%) | 18 | 1.0 | (0.8, 1.4) | 0 (0%) | 0.37 |
| B/Victoria | 21 | 0.9 | (0.8, 1.0) | 0 (0%) | 18 | 0.9 | (0.8, 1.0) | 0 (0%) | 0.62 |
| **A(H3N2) case sera (N=28)** |  |  |  |  |  |  |  |  |  |
| A(H1N1)pdm09 | 20 | 1.3 | (1.1, 1.5) | 4 (20%) | 8 | 1.2 | (0.9, 1.6) | 1 (10%) | 0.63 |
| A(H3N2) | 20 | 10.1 | (7.2, 14.2) | 20 (100%) | 8 | 6.9 | (3.9, 12.0) | 7 (88%) | 0.26 |
| B/Victoria | 20 | 1.0 | (0.8, 1.1) | 0 (0%) | 8 | 0.9 | (0.8, 1.1) | 0 (0%) | 0.86 |
| **B/Victoria case sera (N=18)** |  |  |  |  |  |  |  |  |  |
| A(H1N1)pdm09 | 12 | 1.0 | (0.9, 1.2) | 0 (0%) | 6 | 1.1 | (1.0, 1.3) | 0 (0%) | 0.39 |
| A(H3N2) | 12 | 1.1 | (0.9, 1.2) | 0 (0%) | 6 | 1.0 | (0.9, 1.2) | 0 (0%) | 0.72 |
| B/Victoria | 12 | 13.4 | (6.4, 27.8) | 12 (100%) | 6 | 12.0 | (4.1, 34.9) | 4 (67%) | 0.87 |

Abbreviations: GMFR, geometric mean fold rise; CI, confidence interval.
**Note:** Recombinant hemagglutinin proteins were produced from influenza A/Wisconsin/67/22 (H1N1)pdm09, A/District of Columbia/27/23 (H3N2), and B/Austria/1359417/2021 (Victoria) viral protein sequences, respectively.
<sup>a</sup> Student’s t-test for comparison of acute log<sub>10</sub> bAb concentration-adjusted geometric mean fold rise in bAb against homologous HA of the same influenza virus type/subtype as the case patient’s infecting virus or heterologous HA of other influenza virus type/subtype by case patient vaccination status.

**Figure S1.**
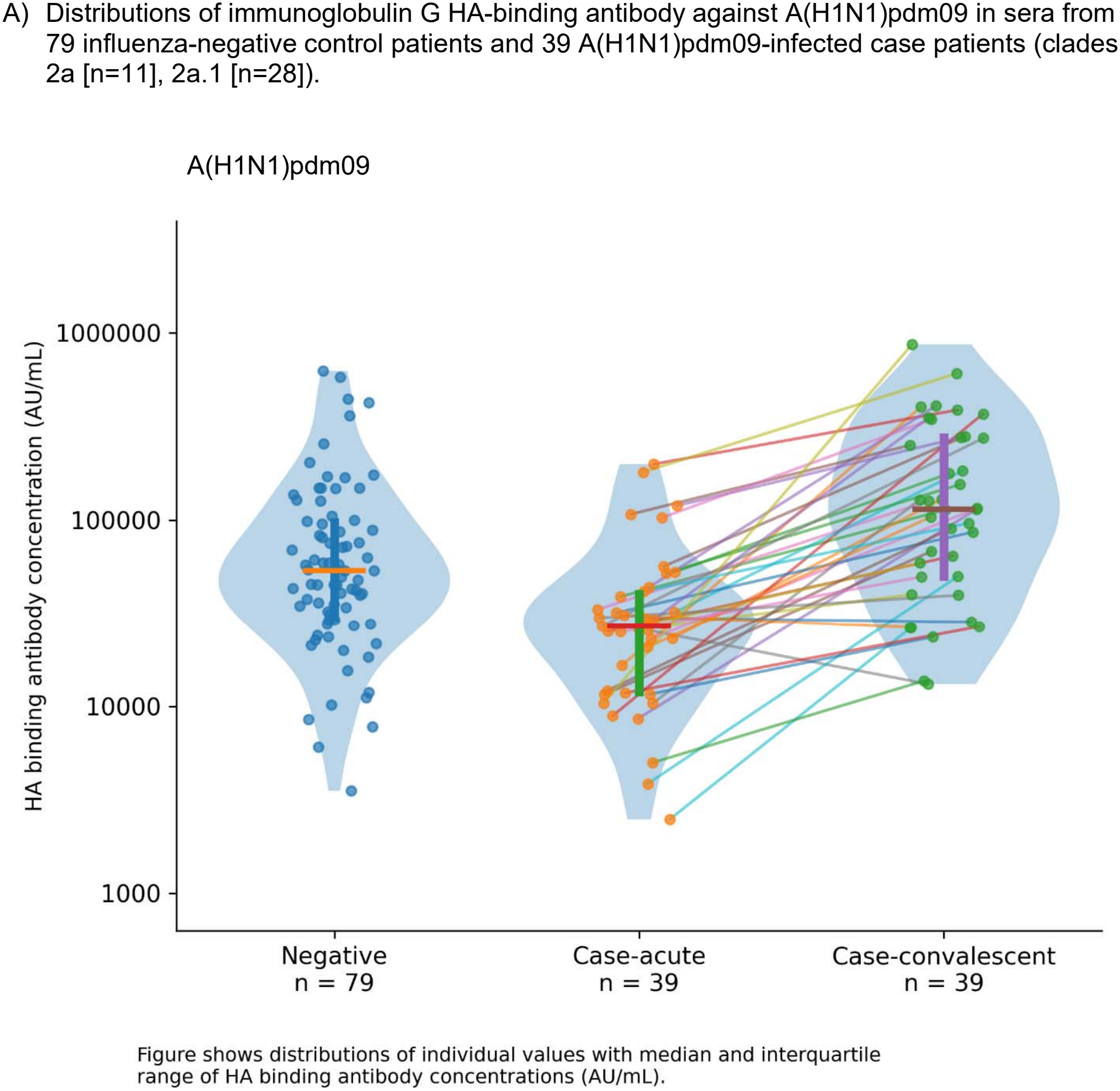
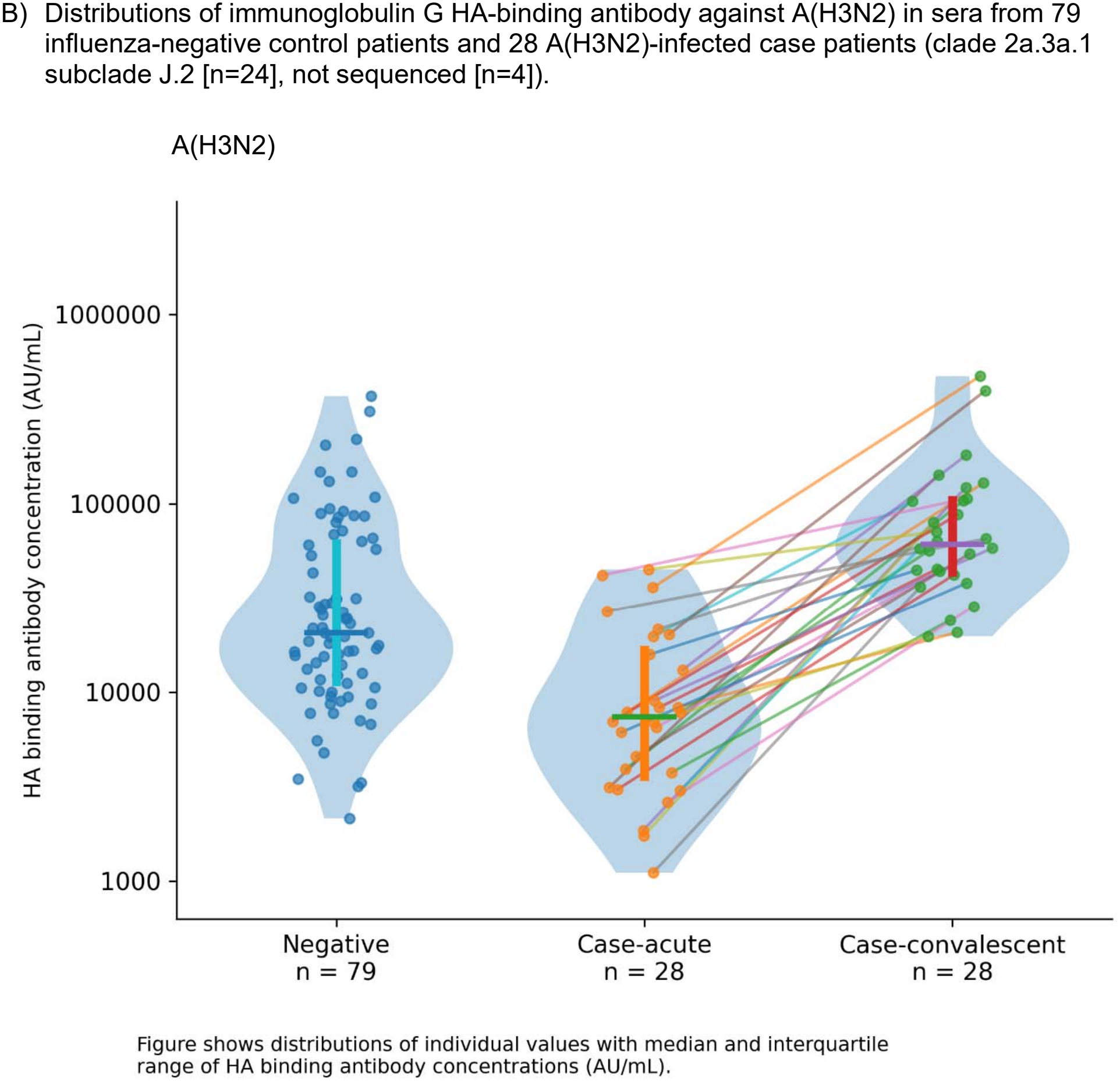
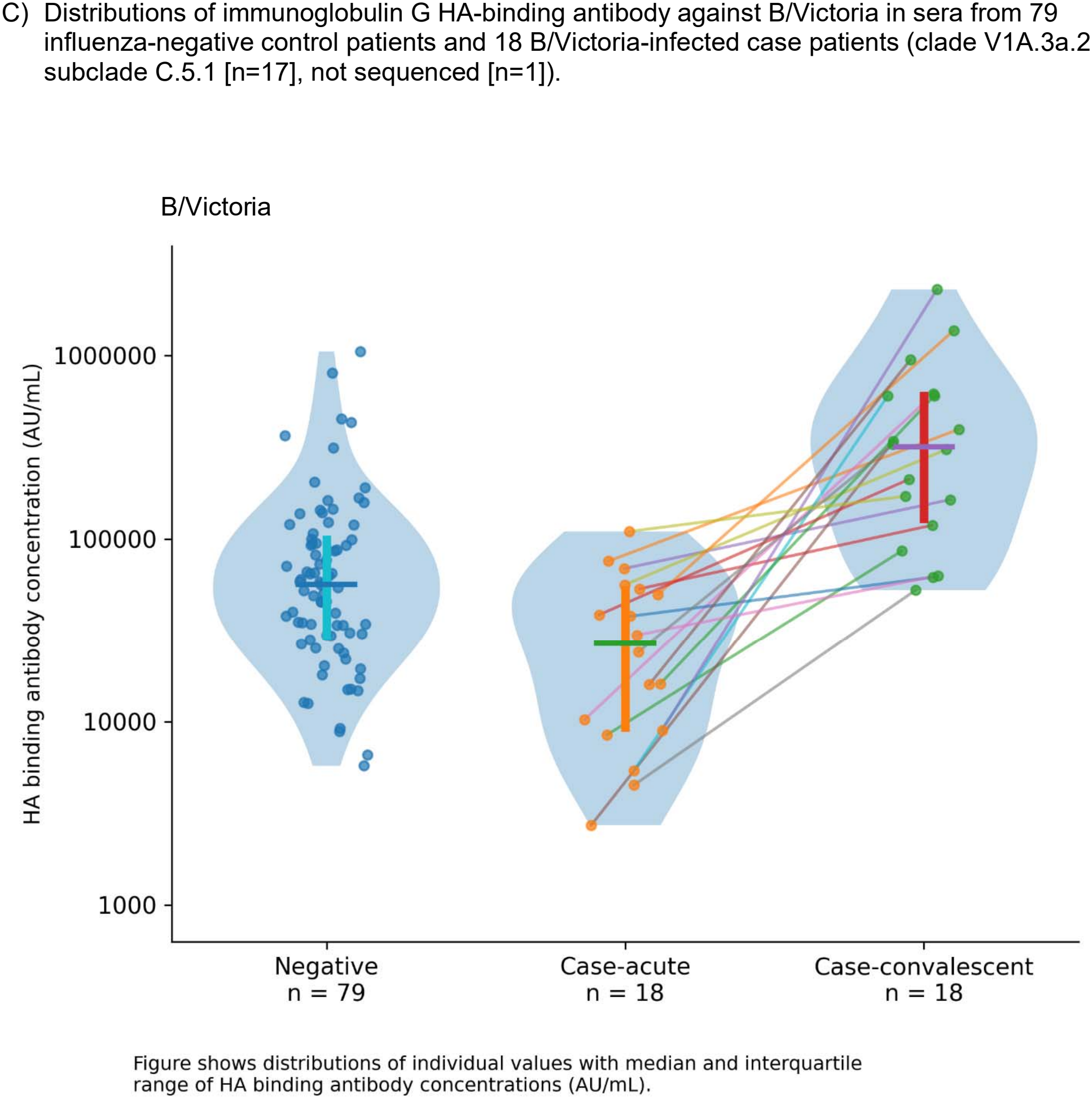
Distribution of serum H1 HA bAb concentrations among influenza-negative controls and influenza case patients infected with the homologous influenza virus type/subtype. **A.** A(H1N1)pdm09 case patient acute and convalescent sera and influenza-negative controls **B.** A(H3N2) case patient acute and convalescent sera and influenza-negative controls **C.** B/Victoria case patient acute and convalescent sera and influenza-negative controls

**Figure S2.**
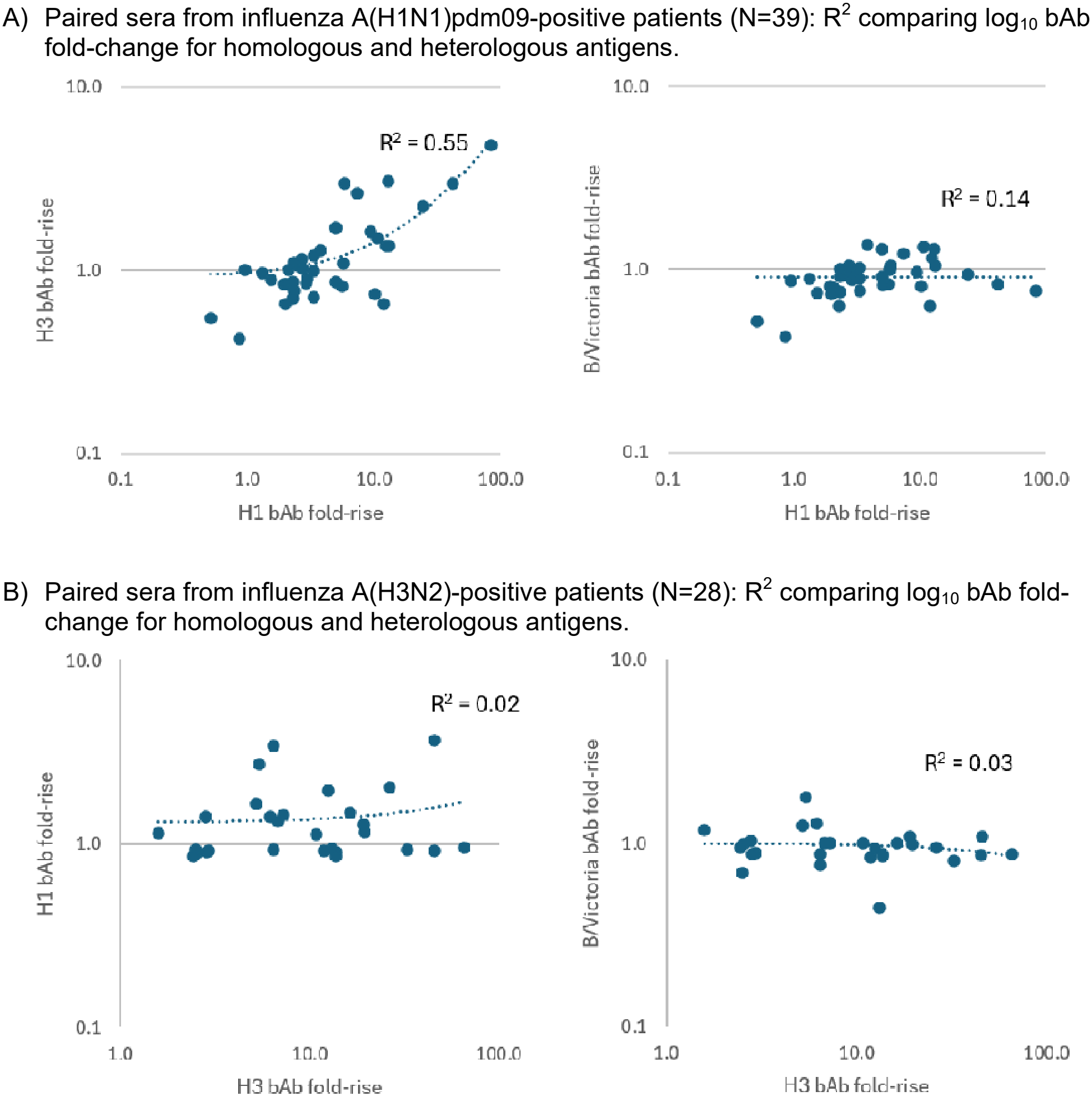
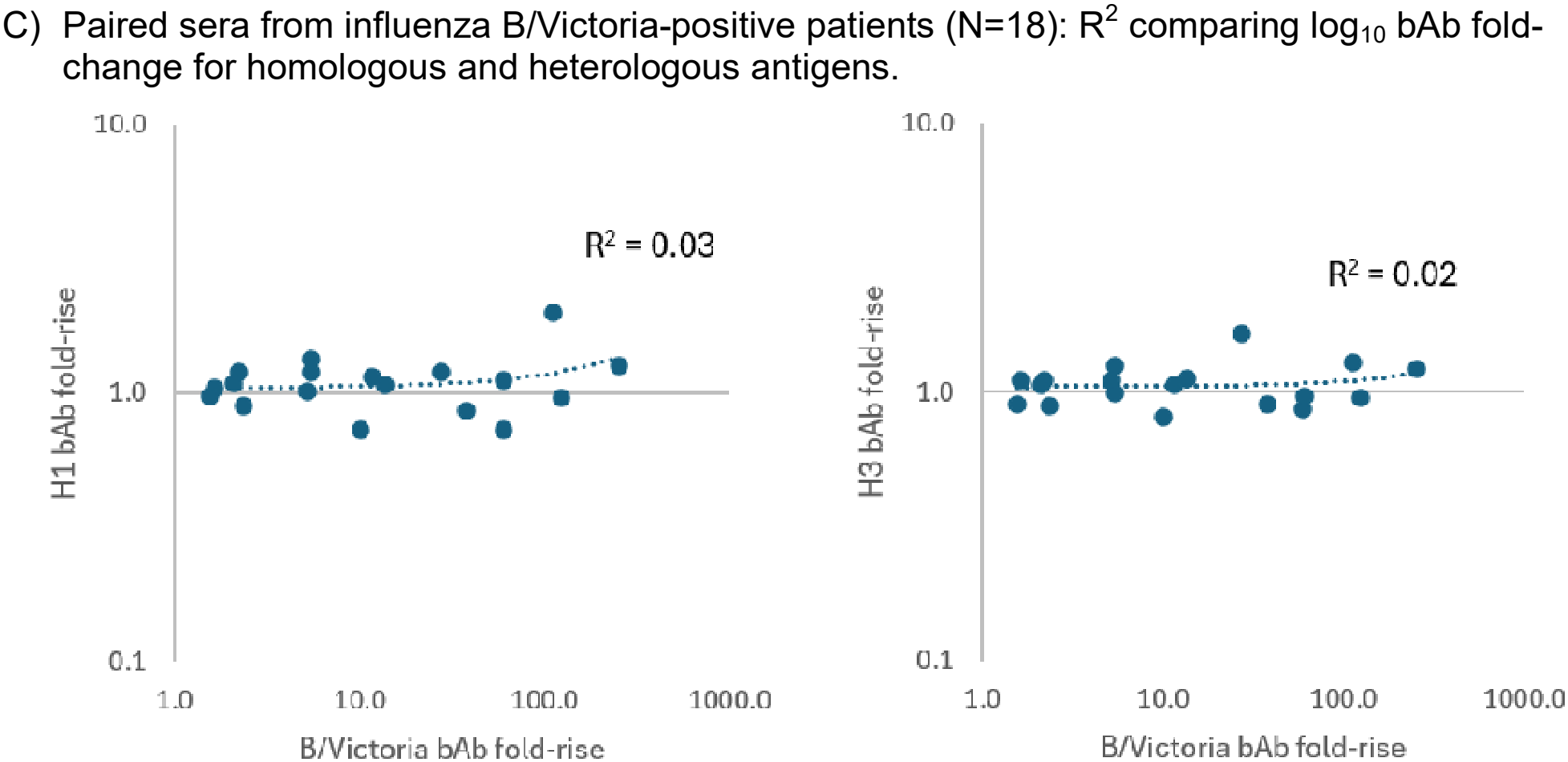
Coefficient of determination (R^2^) comparing log_10_ bAb fold-change for homologous and heterologous antigens. **A.** A(H1N1)pdm09 case patient acute and convalescent sera **B.** A(H3N2) case patient acute and convalescent sera **C.** B/Victoria case patient acute and convalescent sera

